# Greater discouragement about the future is associated with greater walking difficulty than expected from mobility assessments after stroke: an observational study

**DOI:** 10.64898/2026.12.13.26370372

**Authors:** chendong ruan, Tiecheng Wu

## Abstract

**Questions:** Is there discordance between perceived walking difficulty and objectively assessed mobility in stroke survivors? What factors are associated with this discordance?

**Design:** Observational study.

**Participants:** Stroke survivors who complete time up and go test independently

**Outcome measures:** Timed Up and Go test, Functional Ambulation Category and Stroke-Specific Quality of Life Scale.

**Results:** Among 176 stroke survivors, 37.5% reported walking difficulty that differed from that expected based on objectively assessed mobility, with 17.0% reporting greater difficulty and 20.5% reporting less difficulty than expected. Of the SSQOL domains examined, only the Mood domain was associated with discordance classification. Less discouragement about the future was associated with lower odds of reporting greater walking difficulty than expected (OR 0.38, 95% CI 0.21 to 0.70), but not with reporting less walking difficulty than expected (OR 1.42, 95% CI 0.72 to 2.80).

**Conclusion:** Discordance between perceived walking difficulty and objectively assessed mobility was identified in stroke survivors. Greater discouragement about the future is associated with potential underestimation of walking ability.

## Introduction

Mobility limitations are common among stroke survivors, and appropriate assessment of mobility is essential for rehabilitation.^1,2^ Various approaches are available to assess mobility, including performance tests such as the Timed Up and Go (TUG) test and clinician-rated measures such as the Functional Ambulation Category (FAC).^3,4^ Although these objective assessments are widely used in clinical practice, they may not fully characterise mobility in stroke survivors.^5,6^ Moreover, current clinical guidelines emphasise a patient-centred approach that recognises the value of patients’ perspectives.^7–9^ Accordingly, clinicians should consider patients’ perceptions of their own mobility alongside objective assessment results when making clinical decisions.

However, stroke survivors with similar mobility test results may describe different difficulties when walking in daily life. Katzan et al. found that TUG performance explained only 23% of the variance in perceived physical function among stroke survivors, indicating considerable variability in perceived function that could not be accounted for by objective mobility performance alone.^10^ Liphart et al. assessed discordance at the individual level by comparing self-reported balance confidence with objectively measured balance performance. They found that the two assessments were discordant in approximately one third of stroke survivors.^11^ Several studies have explored factors that may help explain discordance between self-reported and objective assessments. Mavaddat et al. suggested that psychological adaptation and social circumstances may help explain why some stroke survivors perceived their health positively despite substantial physical disability, whereas others perceived their health negatively despite relatively mild disability.^12^ In a longitudinal study, Essers et al. suggested that more severe symptoms of depression and anxiety and poorer cognitive function may help explain why self-perceived function initially matched objectively assessed function in some stroke survivors but later diverged from it.^13^

Moore et al. highlighted the potential value of integrating objective assessments with subjective reports to better understand walking recovery after stroke.^14^ Previous studies have reported that fatigue and satisfaction with social roles mediated the relationship between objectively assessed and perceived function,^10^ and that symptoms of depression and anxiety may be associated with discordance between observed and perceived motor function.^13^ Together, these findings suggest that information across multiple health domains may help explain such discordance. However, whether multidimensional information obtained from routine clinical assessments can help explain discordance between perceived walking difficulty and objectively assessed mobility in stroke survivors remains unclear.

Therefore, this study aimed to characterise discordance between objectively assessed mobility and perceived walking difficulty in stroke survivors. The specific objectives were to (1) classify stroke survivors according to the presence and direction of discordance, and (2) identify factors associated with discordance.

## Method

### Design and participants

This observational study involved a cross-sectional analysis of data collected from a registered clinical trial conducted at three hospitals between January 2025 and September 2026 (ClinicalTrials.gov: NCT07113990). Participants were eligible for inclusion if they had a clinical diagnosis of stroke supported by imaging and could complete the TUG test independently without using walking aids. Ethical approval for the secondary analysis was granted by the Auckland Health Research Ethics Committee (AH31633).

### Variables for analysis

The research team selected demographic and clinical assessment outcomes relevant to the study questions from the existing dataset, including the TUG, FAC and Stroke-Specific Quality of Life Scale (SSQOL). No data were missing for any of the variables included in the analyses. The TUG test provided a timed measure of functional mobility. The test required participants to stand from a chair, walk 3 metres, turn at a marker, return to the chair and sit down. A shorter completion time indicated better performance. The FAC provided a clinician’s rating of walking independence. Scores range from 0 to 5, with higher categories indicating greater independence. In this study, TUG duration and FAC scores were used to characterize objectively assessed mobility among stroke survivors.

The SSQOL was developed as a patient-reported measure of health-related quality of life after stroke and comprises 49 items across 12 domains.^15^ In this study, SSQOL items were identified by their domain number followed by their item number within that domain. We used the first item in the Mobility domain (SSQOL-4-1, “Did you have trouble walking?”) to assess patient-reported walking difficulty (PRWD). Responses were scored from 1 to 5, with higher scores indicating less difficulty. Informed by previous research and the clinical experience of the research team, items from the Energy,^10^ Mood,^13^ Personality,^12^ Social Roles^10,12^ and Thinking^13^ domains were selected as potential correlates of discordance between patient-reported and objectively assessed mobility. These items are listed in Supplementary Table 1.

**Table 1.** Participant characteristics and clinical assessments.

| **Characteristic** | **Participants (N = 176)** |
|---|---|
| Age (years) | 60 (49–69) |
| Sex (male/female) | 134 (76.1%) / 42 (23.9%) |
| Paretic side (left/right) | 80 (45.5%) / 96 (54.5%) |
| Stroke type (ischemic/hemorrhagic) | 141 (80.1%) / 35 (19.9%) |
| Site (A/B/C) | 78 (44.3%) / 66 (37.5%) / 32 (18.2%) |
| Time since stroke (days) | 41 (24–61) |
| TUG duration (seconds) | 22.91 (17.91–32.85) |
| FAC | 3 (3–4) |
| PRWD | 4 (3–4) |
| SSQOL | 202 (178–219) |

Data are presented as median (Q1–Q3) or n (%). Site A = Fujian Provincial Hospital Affiliated to Fuzhou University; Site B = Wenzhou Hospital of Traditional Chinese Medicine; Site C = Fujian Provincial People’s Hospital. FAC = Functional Ambulation Category; PRWD = patient-reported walking difficulty; SSQOL = Stroke-Specific Quality of Life Scale; TUG = Timed Up and Go.

### Data analysis

We assumed that stroke survivors with comparable objectively assessed mobility would be expected to report similar levels of walking difficulty. Based on this assumption, we fitted an ordinal logistic regression model with PRWD as the dependent variable and TUG duration and FAC score as independent variables to establish a reference PRWD rating for each participant.

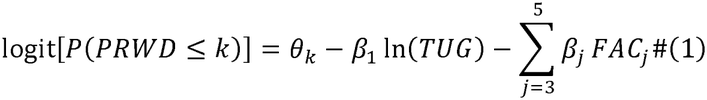

where *θ*_*k*_ represents the threshold for category *k, β*□ and *β*□ represent the regression coefficients, and *FAC*_*j*_ represents the indicator variable for FAC category *j*, with category 2 as the reference. For each participant, the reported PRWD rating was denoted as *PRWD*_*reported*_, and the PRWD category with the highest fitted probability was denoted as *PRWD*_*fit*_ .

Participants were then classified by comparing *PRWD*_*reported*_ with *PRWD*_*fit*_:

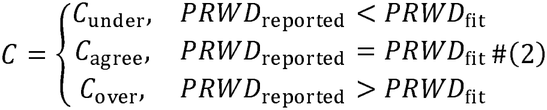

where *C*_*under*_, *C*_*agree*_ and *C*_*over*_ represent potential underestimation, agreement and potential overestimation of walking ability, respectively. For example, if the fitted PRWD rating was 4, a reported rating of 3 would indicate that the participant perceived greater walking difficulty than expected based on their objectively assessed mobility, suggesting a potential underestimation of their walking ability, whereas a reported rating of 5 would indicate less perceived walking difficulty than expected, suggesting a potential overestimation of their walking ability.

To explore whether SSQOL items were associated with discordance classification, we used multinomial logistic regression. Given the limited sample sizes of the smaller outcome categories, we fitted separate models for each SSQOL domain to limit model complexity.^16,17^ Each model included all items from the corresponding domain and adjusted for age, sex and time since stroke.

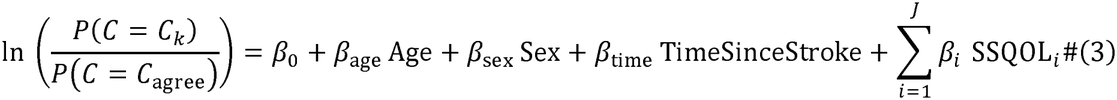

With *C*_*agree*_ as the reference category, *C*_*k*_ denotes either *C*_under_ or *C*_over_. The multinomial logistic model estimated a separate set of coefficients for each comparison. Age was centred at 60 years and scaled per decade. Sex was coded as 1 for male and 0 for female, and time since stroke was scaled per 30 days. *J* is the number of items in the corresponding domain, and *SSQOL*_*i*_ denotes the *i*th item.

As most variables were not normally distributed, descriptive statistics were reported as median (Q1, Q3) or frequency (%), as appropriate. Associations between variables were assessed using Spearman’s rank correlation and reported as *ρ*.^18^ For multiple comparisons across variables, we applied the Holm correction and reported adjusted *p* values.^19^ All analyses used Python 3.11, SciPy 1.17.1 and statsmodels 0.14.6, with a significance threshold of 0.05.

## Results

### Participant characteristics

The dataset comprised 176 people with stroke. Median age was 60 years and median time since stroke was 41 days. Most participants were male and most had experienced an ischaemic stroke. The paretic sides were in similar proportions (Table 1). Although time since stroke and stroke type differed across sites (adjusted *p* values = 0.01 and 0.04, respectively), FAC, TUG and *PRWD*_*reported*_ showed no significant site differences (Table S2). The most frequent score was 4 for both FAC (30.7%) and *PRWD*_*reported*_ (40.3%). But participants with the same combination of FAC and *PRWD*_*reported*_ scores varied in TUG duration (Figure 1). The distributions of individual SSQOL item are presented in Table S3.

**Figure 1.**
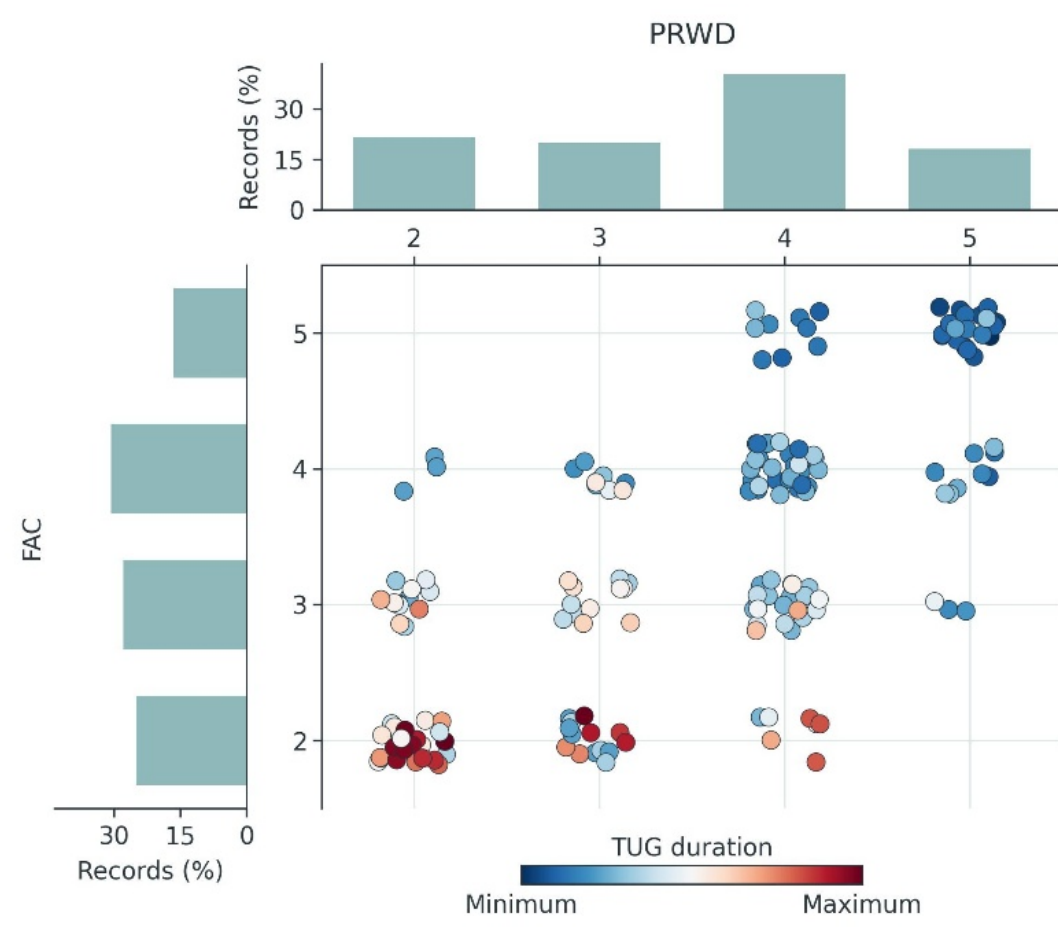
Joint distribution of FAC and PRWD scores with TUG duration. Each dot represents an individual participant, with colour indicating TUG duration from shortest (dark blue) to longest (dark red). The marginal bar charts show the percentage distributions of PRWD and FAC scores. FAC = Functional Ambulation Category; PRWD = patient-reported walking difficulty; TUG = Timed Up and Go.

### Discordance classification

FAC and *PRWD*_*reported*_ were positively correlated (ρ = 0.67). TUG duration was negatively correlated with both FAC (ρ = −0.79) and *PRWD*_*reported*_ (ρ = −0.67). Higher FAC scores and shorter TUG duration were significantly associated with higher PRWDreported ratings in the ordinal logistic regression model (Table 2). There were 110 participants (62.5%) in *C*_agree_, 30 (17.0%) in *C*_under_ and 36 (20.5%) in *C*_over_. Agreement ranged from 59.2% to 65.7% across the four *PRWD*_*reported*_ scores (χ^2^ = 0.63, p = 0.89). The joint distribution of *PRWD*_*reported*_ and *PRWD*_*fit*_ is shown in Figure 2. Table S4 summarises participant characteristics and clinical assessments across the three classifications.

**Table 2.** Ordinal logistic regression of PRWD on TUG duration and FAC.

| **Predictor** | **OR (95% CI)** | **adjusted *p* value** |
|---|---|---|
| ln(TUG) | 0.08 (0.03–0.25) | < 0.01 |
| FAC 3 vs FAC 2 | 2.94 (1.22–7.08) | 0.02 |
| FAC 4 vs FAC 2 | 4.86 (1.79–13.17) | < 0.01 |
| FAC 5 vs FAC 2 | 33.83 (7.95–144.01) | < 0.01 |

ORs indicate the odds of reporting less walking difficulty. P values were adjusted using the Holm method. CI = confidence interval; FAC = Functional Ambulation Category; OR = odds ratio; PRWD = patient-reported walking difficulty; TUG = Timed Up and Go.

**Figure 2.**
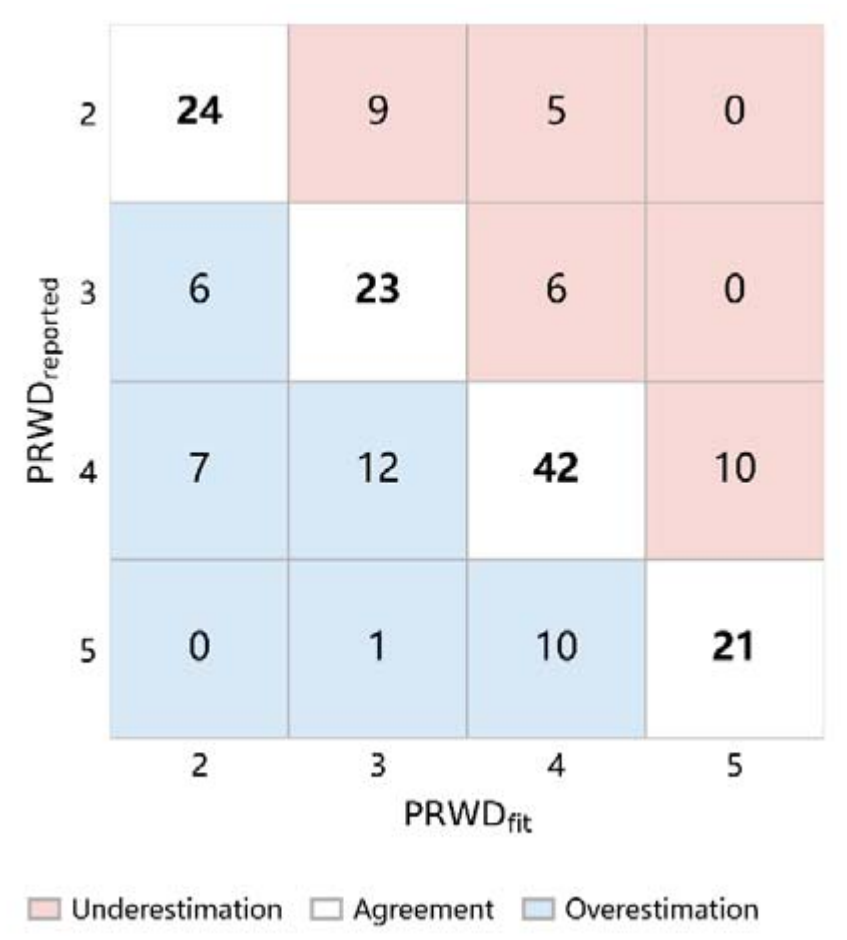
Agreement and discordance between reported and fitted PRWD scores Cell values indicate the number of participants. Diagonal cells (white) indicate agreement, whereas off-diagonal cells indicate underestimation (pink) or overestimation (light blue) of perceived walking function relative to objectively assessed mobility. PRWD = patient-reported walking difficulty.

### Factors associated with discordance

Of the SSQOL domains examined, only the inclusion of items from the Mood domain significantly improved model fit (p <0.01), whereas the inclusion of items from the other domains did not (Table S5). Within the Mood domain, SSQOL-5-1(“I was discouraged about my future.”) was the only item significantly associated with discordance classification (Table 3).

**Table 3.**
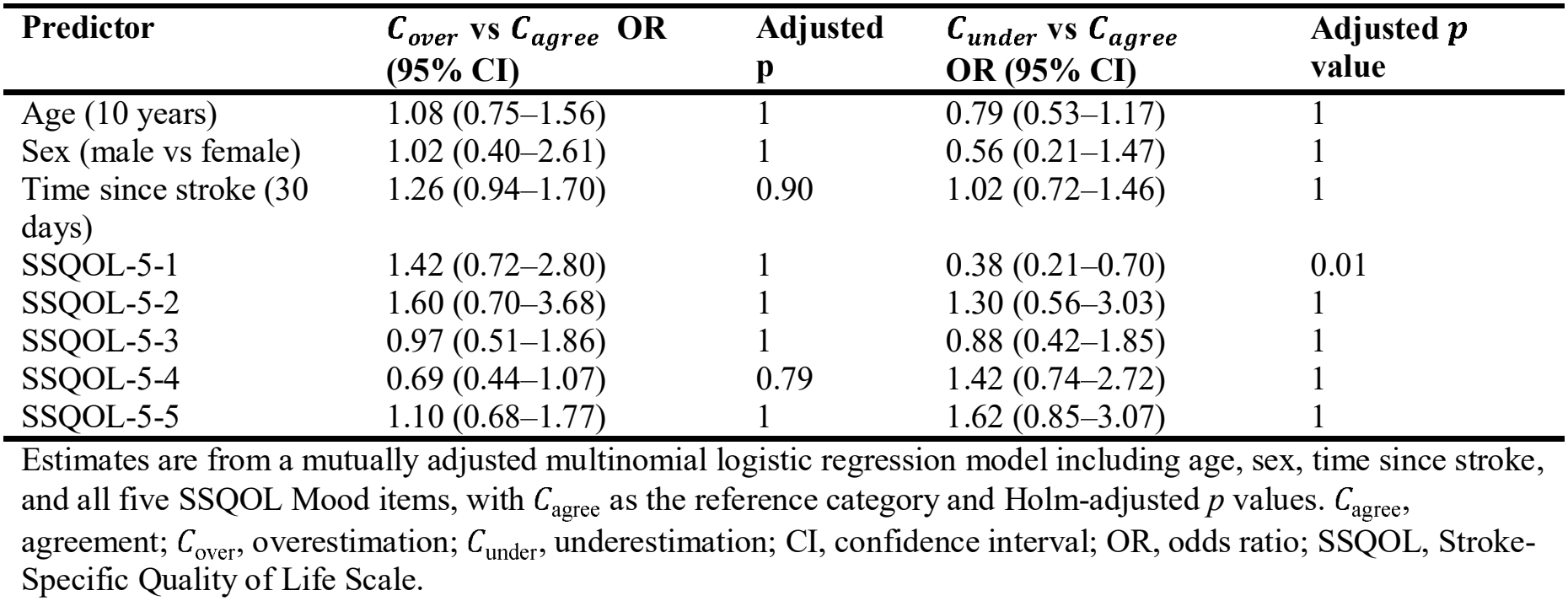
Associations between SSQOL Mood items and discordance classification.

| **Predictor** | ***C<sub>over</sub>*** **vs** ***C<sub>agree</sub>*** **OR (95% CI)** | **Adjusted p** | ***C<sub>under</sub>*** **vs** ***C<sub>agree</sub>*** **OR (95% CI)** | **Adjusted** ***p*** **value** |
|---|---|---|---|---|
| Age (10 years) | 1.08 (0.75–1.56) | 1 | 0.79 (0.53–1.17) | 1 |
| Sex (male vs female) | 1.02 (0.40–2.61) | 1 | 0.56 (0.21–1.47) | 1 |
| Time since stroke (30 days) | 1.26 (0.94–1.70) | 0.90 | 1.02 (0.72–1.46) | 1 |
| SSQOL-5-1 | 1.42 (0.72–2.80) | 1 | 0.38 (0.21–0.70) | 0.01 |
| SSQOL-5-2 | 1.60 (0.70–3.68) | 1 | 1.30 (0.56–3.03) | 1 |
| SSQOL-5-3 | 0.97 (0.51–1.86) | 1 | 0.88 (0.42–1.85) | 1 |
| SSQOL-5-4 | 0.69 (0.44–1.07) | 0.79 | 1.42 (0.74–2.72) | 1 |
| SSQOL-5-5 | 1.10 (0.68–1.77) | 1 | 1.62 (0.85–3.07) | 1 |

Estimates are from a mutually adjusted multinomial logistic regression model including age, sex, time since stroke, and all five SSQOL Mood items, with *C*<sub>agree</sub> as the reference category and Holm-adjusted *p* values. *C*<sub>agree</sub>, agreement; *C*<sub>over</sub>, overestimation; *C*<sub>under</sub>, underestimation; CI, confidence interval; OR, odds ratio; SSQOL, Stroke-Specific Quality of Life Scale.

Less discouragement about the future was associated with lower odds of *C*_under_ relative to *C*_agree_ (OR 0.38, 95% CI 0.21 to 0.70, adjusted p = 0.01), but there was no evidence of an association with *C*_over_ relative to *C*_agree_ (OR 1.42, 95% CI 0.72 to 2.80, adjusted *p* = 1.00).

## Discussion

In our study, 37.5% of participants were classified as discordant based on how their reported walking difficulty differed from the level fitted by their TUG duration and FAC scores. Of the SSQOL domains examined, only the Mood domain was associated with discordance classification. Specifically, participants who felt more discouraged about the future were more likely to report greater walking difficulty than predicted.

Longer TUG duration was associated with lower FAC scores in our cohort, consistent with the correlation reported by Kim et al. in 244 people with subacute stroke (ρ = −0.68)^20^. Silva et al. mapped the selected SSQOL mobility item (SSQOL-4-1) to the walking category (d450) of the International Classification of Functioning, Disability and Health.^21^ Furthermore, scores on this item correlated with TUG duration and FAC scores, indicating that it captures aspects of the mobility construct assessed by these established objective measures. Together, these findings provide conceptual and empirical support for our use of this item to assess PRWD.

However, there is no gold standard for defining discordance between objective and subjective measures of function. Liphart et al. and Essers et al. applied a cut-off to each measure and classified participants into four quadrants.^11,13^ This approach requires a threshold for each measure, and no established threshold was available for dichotomising PRWD in our study. Longhurst et al. used linear regression to estimate balance confidence from TUG performance and quantified discordance as the difference between reported and expected confidence.^22^ However, applying this approach to PRWD would treat transitions between adjacent levels as equivalent across the scale, although successive response categories may represent unequal increments in perceived walking difficulty and clinical impact.^23^ Rather than imposing a linear assumption, we therefore applied ordinal regression, which better reflects the categorical structure of the data.

While Robinson et al. reported an association between psychological factors and perceived walking difficulty in stroke survivors,^5^ our study further reveals a discordance between *PRWD*_*reported*_ and *PRWD*_*fit*_, suggesting that psychological factors help explain why stroke survivors with comparable physical capacity report varying levels of perceived mobility. In contrast, Mavaddat et al. found that stroke survivors with more positive emotional outlooks rated their overall health more favourably,^12^ whereas our results indicated that no SSQOL domains are associated with overestimated their mobility. Besharati et al. showed that inducing negative emotion temporarily heightened awareness of motor deficits in stroke patients, whereas positive emotion did not produce a similar effect.^24^ Choe et al. found that negative emotion was significantly correlated with several gait parameters, while positive emotion was correlated with far fewer.^25^ These findings align with our claim that positive and negative emotions do not exert symmetrical effects on perceived mobility.

Patient subjective ratings are important clues in stroke rehabilitation, yet our study showed that 37.5% of participants had discordant *PRWD*_*reported*_ and *PRWD*_*fit*_ levels, highlighting a potential misalignment between perceived mobility and objective mobility performance. This suggests that when clinicians consider patients’ perceived mobility in clinical practice, the potential influence of psychological factors should be considered. For example, the minimal clinically important difference of an assessment is primarily determined using patient subjective ratings to judge whether longitudinal changes are meaningful. However, most studies estimate the minimal clinically important difference using raw patient subjective ratings,^26,27^ and given that psychological factors can induce bias in these ratings, not controlling for psychological factors may affect the resulting estimates. Our findings further support the recommendations of current stroke rehabilitation guidelines to consider patients’ mood and motivation during rehabilitation,^7,28^ particularly the importance of addressing negative emotions through appropriate psychological support to help patients maintain confidence in their recovery and sustain their engagement in rehabilitation.

This study has several limitations. First, the cross-sectional design precluded an examination of whether different patterns of discordance were associated with subsequent rehabilitation outcomes. Second, although we identified an association between psychological factors, the mechanisms underlying this association remain unclear. Further experimental studies are needed to determine whether changes in emotional states alter the relationship between perceived and objectively assessed mobility.

## Data Availability

All data produced in the present study are available upon reasonable request to the authors

## Acknowledgements

The research team acknowledges the support of the School of Exercise, Sport and Rehabilitation Sciences at the University of Auckland, the College of Rehabilitation Medicine at Fujian University of Traditional Chinese Medicine, and the China Scholarship Council.

## Ethics approval

Ethical approval for this secondary analysis was obtained from the Auckland Health Research Ethics Committee (AH31633).

## Supplementary material

**Table S1.** Details of item in SSQOL.

| Domains | Abbreviation | Items | Responding |
|---|---|---|---|
| Energy | SSQOL-1-1 | I felt tired most of the time. | 1 = Strongly agree/Couldn’t do it at all;<br>…<br>5 = Strongly disagree/No trouble at all |
|  | SSQOL-1-2 | I had to stop and rest during the day. |  |
|  | SSQOL-1-3 | I was too tired to do what I wanted to do. |  |
| Mobility | SSQOL-4-1 | Did you have trouble walking? |  |
|  | SSQOL-4-2 | Did you lose your balance when bending over to or reaching for something? |  |
|  | SSQOL-4-3 | Did you have trouble climbing stairs? |  |
|  | SSQOL-4-4 | Did you have to stop and rest more than you would like when walking or using a wheelchair? |  |
|  | SSQOL-4-5 | Did you have trouble with standing? |  |
|  | SSQOL-4-6 | Did you have trouble getting out of a chair? |  |
| Mood | SSQOL-5-1 | I was discouraged about my future. |  |
|  | SSQOL-5-2 | I wasn't interested in other people or activities. |  |
|  | SSQOL-5-3 | I felt withdrawn from other people. |  |
|  | SSQOL-5-4 | I had little confidence in myself. |  |
|  | SSQOL-5-5 | I was not interested in food. |  |
| Personality | SSQOL-6-1 | I was irritable. |  |
|  | SSQOL-6-2 | I was impatient with others. |  |
|  | SSQOL-6-3 | My personality has changed. |  |
| Social roles | SSQOL-8-1 | I didn't go out as often as I would like. |  |
|  | SSQOL-8-2 | I did my hobbies and recreation for shorter periods of time than I would like. |  |
|  | SSQOL-8-3 | I didn't see as many of my friends as I would like. |  |
|  | SSQOL-8-4 | I had sex less often than I would like. |  |
|  | SSQOL-8-5 | My physical condition interfered with my social life. |  |
| Thinking | SSQOL-9-1 | It was hard for me to concentrate. |  |
|  | SSQOL-9-2 | I had trouble remembering things. |  |
|  | SSQOL-9-3 | I had to write things down to remember them. |  |

**Table S2.** Participant Characteristics and Clinical Assessments by Site.

| Characteristic | Site A (N=78) | Site B (N=66) | Site C (N=32) | Adjusted *p* |
|---|---|---|---|---|
| Age (years) | 60 (54–70) | 60 (51–70) | 54 (46–65) | 0.28 |
| Sex (male / female) | 68 (87.2%) / 10 (12.8%) | 45 (68.2%) / 21 (31.8%) | 21 (65.6%) / 11 (34.4%) | 0.06 |
| Paretic side (left / right) | 37 (47.4%) / 41 (52.6%) | 33 (50.0%) / 33 (50.0%) | 10 (31.2%) / 22 (68.8%) | 0.58 |
| Stroke type (ischemic / hemorrhagic) | 54 (69.2%) / 24 (30.8%) | 58 (87.9%) / 8 (12.1%) | 29 (90.6%) / 3 (9.4%) | 0.04 |
| Time since stroke (days) | 42 (29–61) | 26 (18–65) | 57 (43–58) | 0.01 |
| TUG duration (seconds) | 21.95 (15.73–28.72) | 23.54 (20.24–37.40) | 25.25 (17.90–33.27) | 0.14 |
| FAC | 4 (2–4) | 3 (2–4) | 3 (3–4) | 0.98 |
| PRWD | 4 (3–4) | 4 (3–4) | 4 (2–4) | 0.98 |
| SS-QOL | 202 (174–229) | 204 (185–215) | 185 (165–210) | 0.26 |

**Table S3.** Distribution of SS-QOL item responses.

| **SS-QOL item** | **1 (%)** | **2 (%)** | **3 (%)** | **4 (%)** | **5 (%)** |
|---|---|---|---|---|---|
| **Energy** |  |  |  |  |  |
| SSQOL-1-1 | 2.8 | 12.5 | 4.5 | 25.6 | 54.5 |
| SSQOL-1-2 | 2.3 | 13.6 | 4.0 | 18.2 | 61.9 |
| SSQOL-1-3 | 1.7 | 2.3 | 2.8 | 16.5 | 76.7 |
| **Mobility** |  |  |  |  |  |
| SSQOL-4-1 | 0.0 | 21.6 | 19.9 | 40.3 | 18.2 |
| SSQOL-4-2 | 15.3 | 8.0 | 14.8 | 25.0 | 36.9 |
| SSQOL-4-3 | 19.9 | 10.8 | 19.3 | 23.3 | 26.7 |
| SSQOL-4-4 | 0.6 | 0.6 | 5.7 | 17.6 | 75.6 |
| SSQOL-4-5 | 0.6 | 2.3 | 4.5 | 18.8 | 73.9 |
| SSQOL-4-6 | 0.0 | 4.0 | 4.5 | 15.3 | 76.1 |
| **Domain 5** |  |  |  |  |  |
| SSQOL-5-1 | 2.8 | 9.1 | 5.7 | 18.8 | 63.6 |
| SSQOL-5-2 | 3.4 | 7.4 | 6.2 | 18.2 | 64.8 |
| SSQOL-5-3 | 4.0 | 9.1 | 5.1 | 15.3 | 66.5 |
| SSQOL-5-4 | 3.4 | 10.8 | 8.0 | 11.9 | 65.9 |
| SSQOL-5-5 | 1.1 | 5.7 | 2.3 | 11.9 | 79.0 |
| **Personality** |  |  |  |  |  |
| SSQOL-6-1 | 1.1 | 10.2 | 6.8 | 21.0 | 60.8 |
| SSQOL-6-2 | 1.7 | 10.8 | 5.7 | 20.5 | 61.4 |
| SSQOL-6-3 | 1.1 | 13.1 | 5.1 | 17.6 | 63.1 |
| **Social roles** |  |  |  |  |  |
| SSQOL-8-1 | 16.5 | 17.0 | 18.2 | 17.6 | 30.7 |
| SSQOL-8-2 | 15.3 | 22.2 | 17.6 | 14.8 | 30.1 |
| SSQOL-8-3 | 15.3 | 21.6 | 14.8 | 10.2 | 38.1 |
| SSQOL-8-4 | 19.9 | 11.9 | 43.2 | 4.0 | 21.0 |
| SSQOL-8-5 | 14.2 | 25.0 | 10.8 | 15.9 | 34.1 |
| **Thinking** |  |  |  |  |  |
| SSQOL-9-1 | 4.5 | 10.8 | 4.0 | 25.0 | 55.7 |
| SSQOL-9-2 | 2.8 | 21.6 | 11.9 | 26.7 | 36.9 |
| SSQOL-9-3 | 3.4 | 11.4 | 8.0 | 14.2 | 63.1 |

**Table S4.** Participant Characteristics and Clinical Assessments by discordance category.

| **Characteristic** | ***C<sub>under</sub>* (n = 30)** | ***C<sub>agree</sub>* (n = 110)** | ***C<sub>over</sub>* (n = 36)** |
|---|---|---|---|
| Age (years) | 58 (48–66) | 61 (50–70) | 61 (54–69) |
| Sex |  |  |  |
| Male | 20 (66.7%) | 86 (78.2%) | 28 (77.8%) |
| Female | 10 (33.3%) | 24 (21.8%) | 8 (22.2%) |
| **Characteristic** | ***C<sub>under</sub>* (n = 30)** | ***C<sub>agree</sub>* (n = 110)** | ***C<sub>over</sub>* (n = 36)** |
| Paretic side |  |  |  |
| Left | 13 (43.3%) | 49 (44.5%) | 18 (50.0%) |
| Right | 17 (56.7%) | 61 (55.5%) | 18 (50.0%) |
| Stroke type |  |  |  |
| Ischemic | 23 (76.7%) | 92 (83.6%) | 26 (72.2%) |
| Hemorrhagic | 7 (23.3%) | 18 (16.4%) | 10 (27.8%) |
| Time since stroke (days) | 43 (25–58) | 40 (21–61) | 45 (29–66) |
| TUG duration (seconds) | 21.63 (18.00–25.59) | 22.23 (16.55–33.05) | 29.73 (22.90–41.68) |
| FAC | 4 (3–5) | 4 (2–4) | 3 (2–3) |
| PRWD | 3 (2–4) | 4 (3–4) | 4 (4–5) |
| MBI total score | 87 (81–97) | 85 (72–98) | 85 (71–94) |
| SS-QOL total score | 181 (170–206) | 206 (178–226) | 201 (185–217) |

**Table S5.**
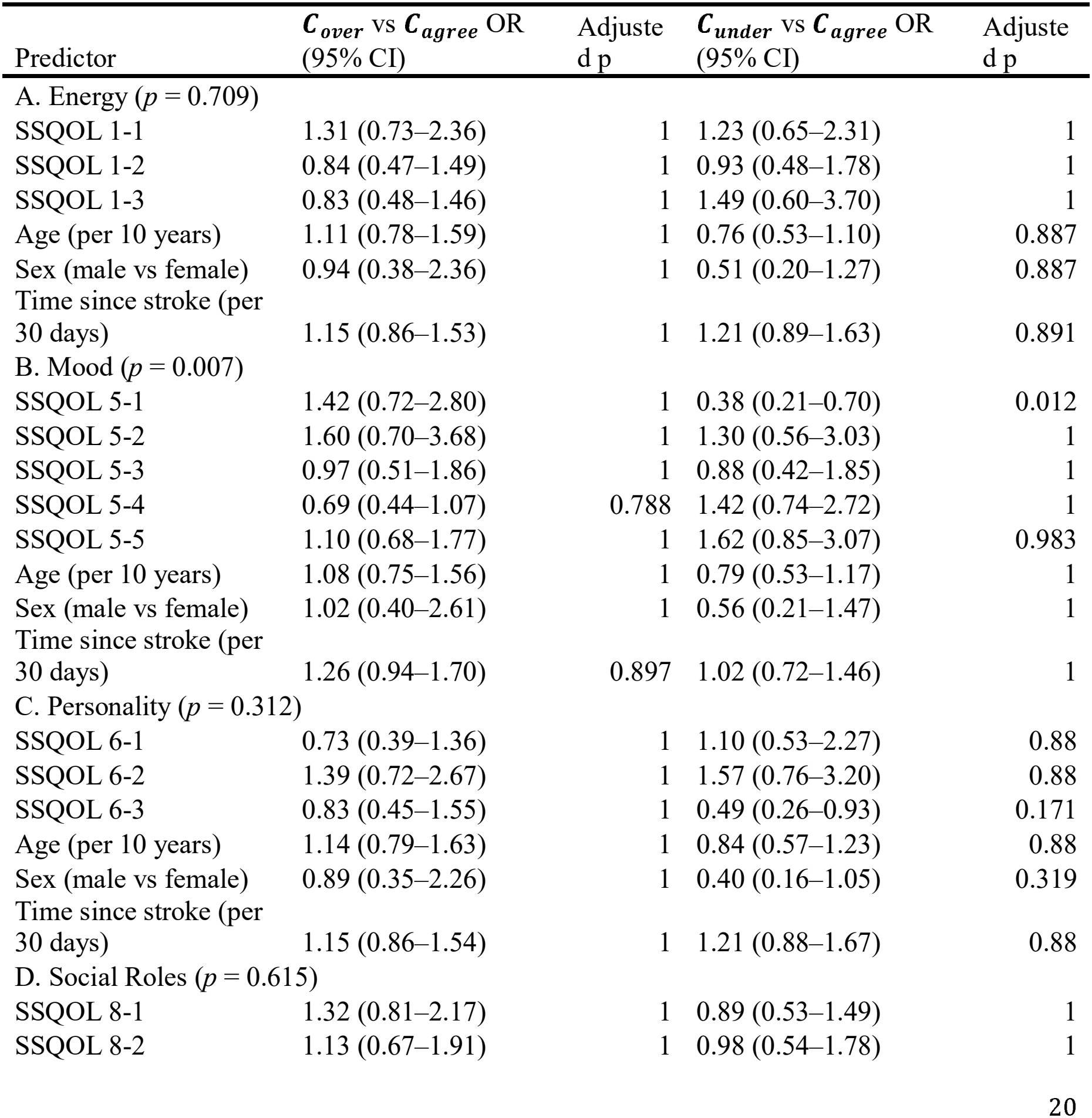
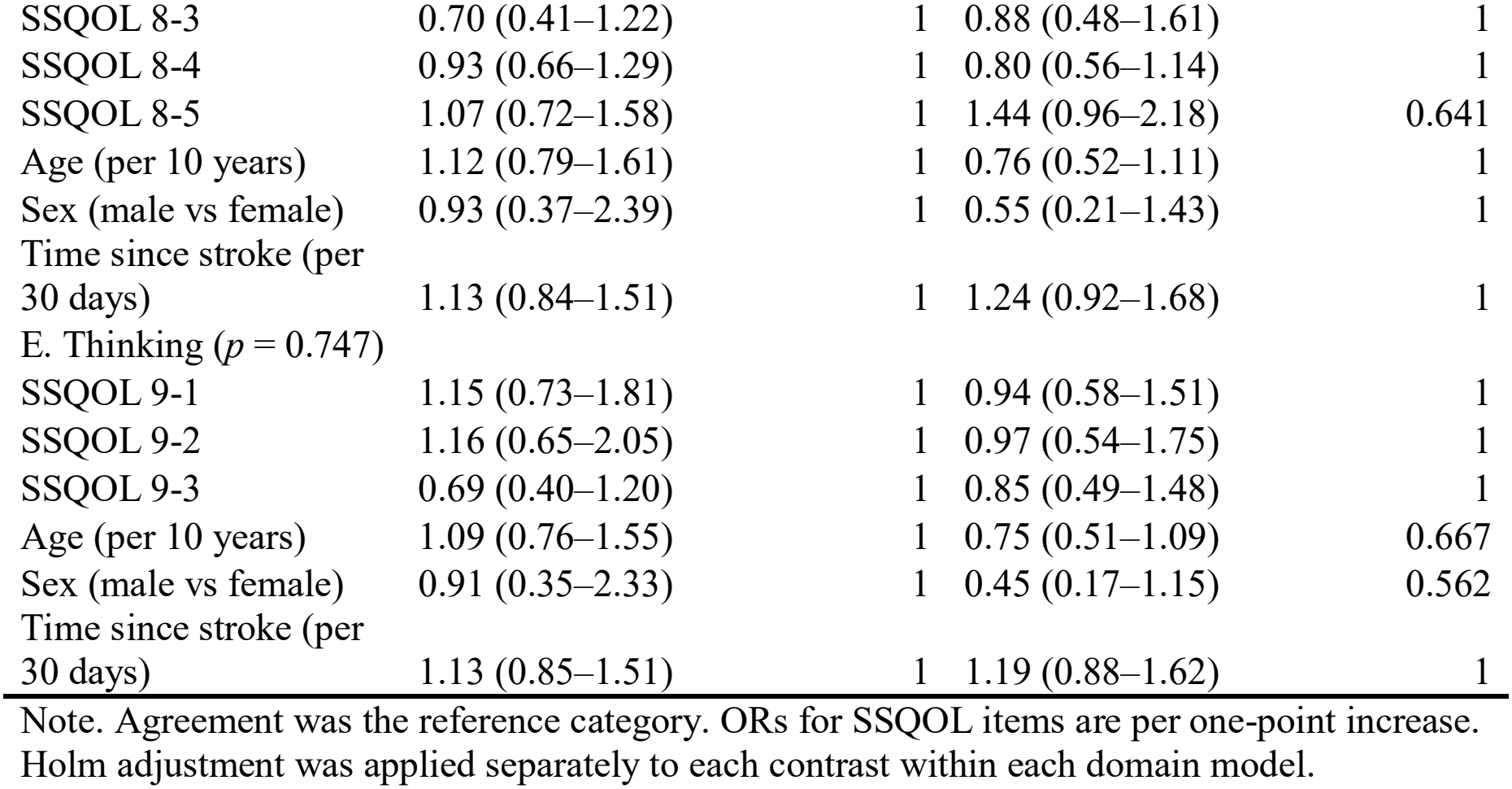
Multinomial Logistic Regression of Walking Rating Discordance by SSQOL Domain.

